# Joint associations of planetary health diet and active commuting with metabolic health: A cross-sectional analysis of the Healthy Finland Study

**DOI:** 10.64898/2026.12.22.26371244

**Authors:** Laura Joensuu, Tiina Suikki, Pekka Tiittanen, Karim Abu-Omar, Satu Männistö, Jaana I. Halonen

## Abstract

**Background:** Dietary and physical activity patterns that promote both human and planetary health are of increasing public health interest. We examined the independent and joint associations of adherence to the planetary health diet (PHD) and active commuting with metabolic syndrome (MetS) and its components.

**Methods:** This cross-sectional population-based study included 2,095 adults from the Healthy Finland Study 2022–2023 (mean age 44 years; 50% women). Adherence to the PHD was assessed using a 13-component planetary health diet score (PHDS) derived from a validated Food Frequency Questionnaire. We estimated annual active commuting in metabolic equivalent hours per week (MET-h/week) from self-reported walking and cycling frequency and distance to work or school. MetS was defined according to the 2009 Joint Interim Statement criteria and clinical measures of metabolic health. Joint associations were examined using nine exposure categories combining low (0–3 points), medium (4–5 p), or high (>5 p) PHDS with low (0 MET-h/week), medium (>0–7.5 MET-h/week) or high (>7.5 MET-h/week) active commuting in logistic regression models. Associations of continuous PHDS and active commuting with individual metabolic components were assessed using linear regression. Survey weights accounted for sampling and non-response.

**Results:** MetS prevalence was 33%, mean PHDS was 4.0, and 67% reported no active commuting. Only 4% adhered to both high PHD and high active commuting. Compared with low adherence to both behaviors, high adherence to both was associated with lower odds of MetS (OR 0.31 [95% CI 0.14, 0.69]). Higher PHDS and active commuting were both associated with lower waist circumference (β -0.90 [-1.33, -0.46]; β -0.25 [-0.36, -0.14], respectively). Higher PHDS was associated with lower triglycerides (log-transformed β -0.02 [-0.03, -0.01]), systolic (β -0.63 [-1.04, -0.21]) and diastolic (β -0.51, [-0.77, -0.26]) blood pressure, while active commuting was associated with higher high-density lipoprotein (β 0.004 [0.001, 0.007]).

**Conclusions:** Sustainable dietary and physical activity behaviors may contribute to both metabolic and planetary health. Efforts to develop a planetary health physical activity index are needed to gain further insights into sustainable health behaviours.

## Background

Ongoing climate change and biodiversity loss have increased attention towards lifestyle behaviors compatible with planetary boundaries.^1^ Sustainable lifestyle behaviors include plant-based diets and active transport, such as walking and cycling.^2,3^ Food systems and transport are major contributors to global greenhouse gas emissions.^4^ Shifting towards recommended diets and promoting active rather than motorized travel could help reduce these environmental impacts. However, adherence to sustainable behaviors remains limited: in Finland, only 15–20% of adults meet the recommended consumption of vegetables, fruits and berries,^5^ and most journeys under five kilometers are made by car.^6^

Beyond their environmental benefits, both diets and transport behaviors are important determinants of metabolic health. Adherence to a planetary health diet (PHD), characterized by predominantly plant-based food choices rich in whole grains, vegetables, fruits, legumes and nuts, and low in red meat and other foods with a high environmental footprint,^7^ has been associated with several favorable metabolic health indicators, including smaller waist circumference, higher high-density lipoprotein (HDL) cholesterol, lower triglyceride concentrations and lower risk of hypertension.^8–10^ Similarly, active commuting, a subcategory of active travel characterized by regularity, has been associated with favorable metabolic health outcomes, including improved insulin sensitivity, favorable lipid metabolism, reduced abdominal obesity, and lower odds for metabolic syndrome (MetS).^11,12^

While the associations of PHD adherence and active commuting with metabolic health have been examined separately,^12,13^ their joint associations are not well understood. Therefore, we studied whether greater adherence to sustainable lifestyle behaviors was associated with a more favorable metabolic milieu, namely the prevalence of MetS and its individual components in a nationally representative sample of Finnish adults. This evidence is relevant for the development of public health policies and strategies that simultaneously promote human and planetary health.

## Methods

### Study design and population

The Healthy Finland Study is a nationally representative study conducted by the Finnish Institute for Health and Welfare that builds on Finland’s long tradition of population-based health monitoring.^14^ The study population of the data collection in 2022–2023 comprised Finnish adults aged 20 years or older. We used a subsample of the study in which 9,973 randomly selected participants were invited to participate in a health examination, and of whom 5,749 attended between January and June 2023 (participation rate 58%) (Figure 1). The participants underwent a health examination and were asked to complete questionnaires on sociodemographic characteristics, diet and commuting habits, and other health-related behaviors. The final analytical sample consisted of 2,095 participants with complete data on the exposures, outcomes, and covariates (Figure 1). We used survey weights to account for the sampling design, non-response, and differences between the analytical sample and the target population.

**Figure 1.**
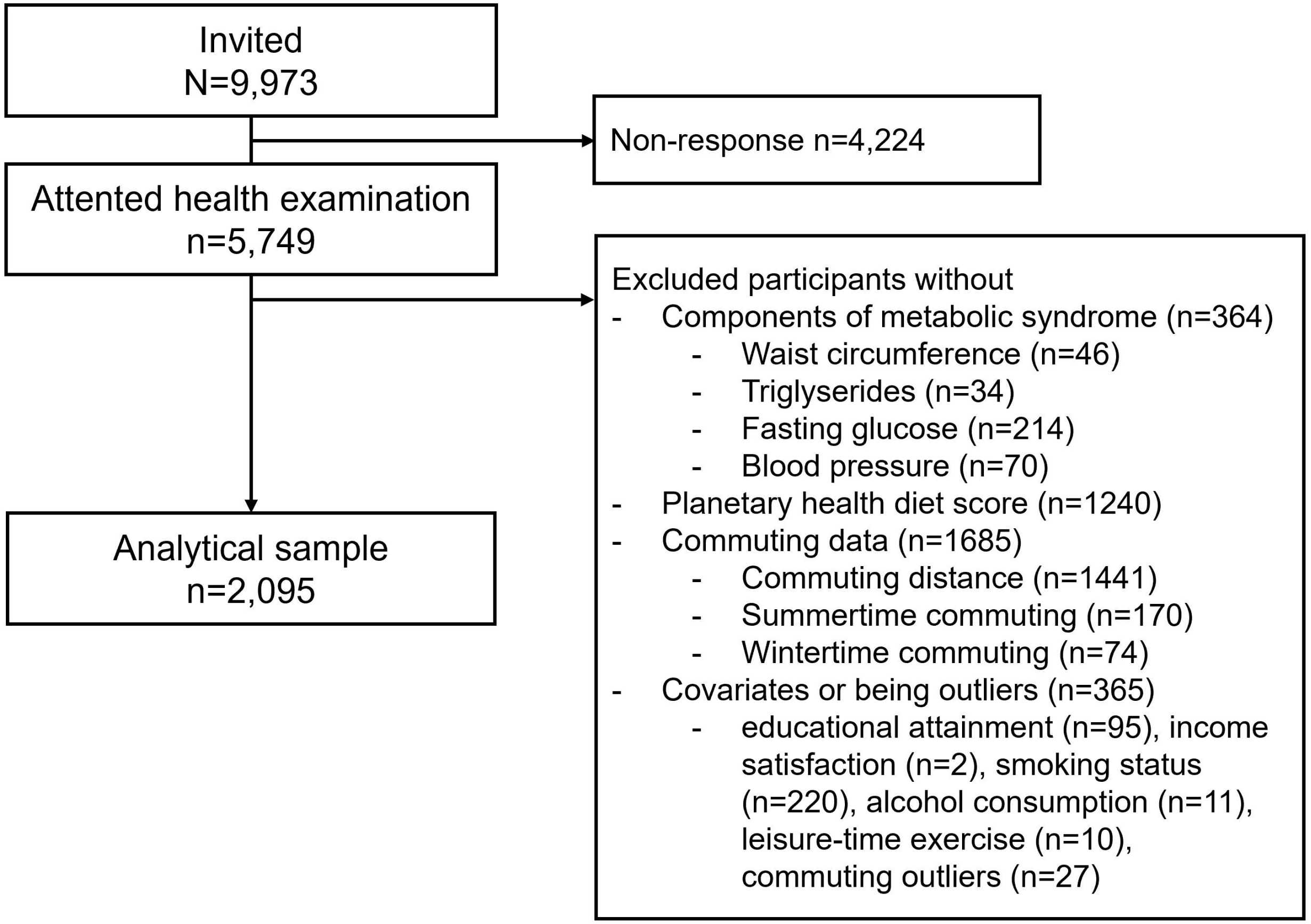
Flow chart of study participants.

The ethical reviews were conducted by the Institutional Review Board of THL and the Helsinki and Uusimaa Hospital District Regional Committee on Medical Research Ethics (decision number HUS/900/2022). The study adhered to the Declaration of Helsinki, the ethical principles for medical research involving human subjects, and the European Code of Conduct for Research Integrity. All participants who attended the health examination provided written informed consent.^14^ The present study is reported in accordance with the STROBE guidelines.^15^

### Exposures

We used two indicators of sustainable lifestyle behaviors as exposures.

*Planetary health diet score (PHDS)* is an energy-standardized dietary index based on the EAT-Lancet Planetary Health Diet^16^ adapted for the Finnish food culture.^17^ The overall diet quality score was derived from responses to a validated food frequency questionnaire comprising 135 food items, which assessed habitual diet over the past 12 months.^18,19^ The reported food consumption data were classified into 13 food group components included in the PHDS and standardized to a daily energy intake of 2,500 kcal. For each component, a score of 0 was assigned when the intake did not meet the corresponding PHD target and 1 when the target was met, resulting in a total score ranging from 0 to 13. Higher scores indicate greater adherence to the PHD.^17^

The 13 food group components and their respective targets were whole grains (≥ 232g/d), vegetables (≥300g/d), potatoes (≤100g/d), fruits and berries (≥200g/d), dairy foods (≤500g/d), red meat and processed meat (≤28g/d), poultry (≤58g/d), eggs (≤25g/d), fish (≤100g/d), legumes (≥75g/d), nuts and seeds (≥25g/d), ratio of unsaturated and saturated fats (≥2.0), and sucrose (≤31g/d).^17^ Higher PHDS has previously been associated with metabolically beneficial serum metabolites in the Finnish population.^20^

### Annual active commuting

We estimated weekly active commuting volume expressed as metabolic equivalent task hours per week (MET-h/week) based on self-reported commuting mode to school or work, frequency, distance, and standard MET conversions for walking and cycling.^21^ In detail, participants reported whether they 1) walked the whole way, 2) cycled the whole way, 3) used public transport with ≥1 km walking or cycling, 4) used public transport with <1 km walking or cycling, or 5) used private car (as a passenger or driver), including the weekly frequency for using each commuting mode. Active commuting was defined as walking or cycling the whole commute. Summertime and wintertime commuting behaviors were reported separately. Reported frequencies were converted as follows: “never” (0 days), “1–2 days per week” (1.5 days), “3–4 days per week” (3.5), and “5 days or more often” (5 days) and were summed across walking and cycling. A maximum number of seven commuting days per week was applied if summed frequencies were higher. Participants additionally reported their one-way commuting distance in kilometers, which was multiplied by two for daily distance. To account for seasonal variation, annual active commuting volume was calculated as a weighted average of summer and winter commuting activity.^21^

Finally, we used METs recommended for active travel in the Global Physical Activity Questionnaire Analysis Guide (walking and cycling: 4 METs),^22,23^ and corresponding average walking and cycling speeds (km/h) derived from the Compendium of Physical Activities (walking: 5 km/h, cycling: 15 km/h)^24^ to convert commuting distance and frequency into annual active commuting (MET-h/week).

### Outcomes

We used metabolic health markers measured during the health examination by trained study nurses as outcomes.

*Metabolic syndrome (MetS)* was defined according to the Joint Interim Statement (JIS) 2009 criteria,^25^ consistent with previous studies.^26^ Participants were classified as having MetS if they met at least three of the following five criteria: 1) increased waist circumference (European population cut-offs; men: ≥94 cm, women: ≥80 cm); 2) triglycerides (TG) ≥1.7 mmol/L (150 mg/dL); 3) low HDL; men: <1.03 mmol/L (40 mg/dL), women <1.3 mmol/L (50 mg/dL); 4) fasting glucose ≥5.6 mmol/L (100 mg/dL) or glucose-lowering medication; 5) blood pressure ≥130/85 mm Hg or antihypertensive medication. The JIS criteria have shown strong agreement with other commonly used definitions of MetS in the Finnish population.^27^ In addition to MetS, we examined its individual components as markers of metabolic health.

### Confounders and covariates

We considered age, gender, marital status, urban/rural residence, educational attainment (age and sex-specific tertiles of educational years), and income satisfaction (on a Likert scale 1–5) as potential confounders. We additionally used lifestyle factors as covariates. These included smoking status (current, former, never; current smokers were defined as those who reported smoking during the last year, former as those who had not smoked during the past year, and never smokers had never smoked or had smoked a maximum of 100 times during their lifetime), alcohol consumption (g/day, based on reported units of beer, cider, long drink or a similar mixed drink, wine or spirits during the past seven days, one unit equals 12g of ethanol), and being a regular leisure-time exerciser (assessed by Saltin-Grimby Physical Activity Level Scale; exercises were those with answers: “In my leisure time I exercise several hours a week. This includes running, jogging, cross country skiing, fitness training, swimming, ball games, and strenuous garden work”, or “In my leisure time I practice regularly strenuous sport several times per week. This includes competitive sports such as running, orienteering, cross-country skiing, swimming and ball games”).

### Statistical analysis

Convergent validity of the exposure measures was assessed using correlation analyses. The correlation between PHDS and the updated Recommended Finnish Diet Score has previously been assessed (Spearman’s r = 0.43, p < 0.001).^28^ For active commuting, we used a separate questionnaire item assessing the frequency of walking and cycling during summer and winter, including both commuting and leisure-time physical activity. The Spearman correlation between active commuting and overall walking/cycling frequency was r = 0.39 (p < 0.001).

Survey weights were applied in all primary analyses to obtain population-representative estimates. We used the survey and svyVGAM packages in R. The survey design object incorporated information on primary sampling units, sampling strata, and survey weights. Inverse probability weights were calculated based on age, sex, marital status, educational attainment, residential area, and language.^14^ We also present the unweighted results in the Supplement for reference (Supplemental Tables 1–2 and Supplemental Figures 3–4).

Prior to the analyses, extreme values of active commuting (>99th percentile) were trimmed. The Pearson correlation coefficient was used to assess the correlation between the continuous exposure variables. Further, both exposures were categorized into three groups based on the observed sample distributions and prior literature (Supplemental Figure 1). PHDS was categorized as low (0–3 points), medium (4–5 points), and high (>5 points). Active commuting was categorized as low (0 MET-h/week), medium (>0–7.5 MET-h/week), and high (>7.5 MET-h/week, exceeding the minimum aerobic threshold in the current physical activity guidelines^29^).

Joint associations of PHDS and active commuting were examined using nine combined exposure categories: low, medium or high PHDS combined with low, medium or high active commuting. The low PHDS–low active commuting category served as the reference. For MetS, odds ratios (OR) and 95% Confidence Intervals (CI) across the combined exposure categories were estimated using logistic regression and visualized with heatmaps. Model 1 was adjusted for age and sex; Model 2 additionally for marital status, living region, educational attainment, and income satisfaction; Model 3 further for smoking status, alcohol consumption, and for being a regular leisure-time exerciser.

Linear regression models were used to investigate the main effects of the two sustainable lifestyle behaviors with the individual components of MetS. Model assumptions were inspected using residual plots, histograms, and normal Q–Q plots. Skewed outcomes (triglycerides and fasting glucose) were log-transformed. Model specifications were similar as previously except that the PHDS and active commuting were included as separate continuous exposures. We additionally used a PHDS × active commuting interaction term in separate models to explore potential synergy effects between the two sustainable lifestyles.

A priori power calculations indicated that the sample size was sufficient for the main logistic regression analyses of MetS. With a total sample of 2,095 participants and an estimated MetS prevalence of approximately 40% in Finland,^30^ more than 800 outcome events were expected, substantially exceeding the commonly recommended minimum of ten events per analysis variable (in this case, corresponding to a minimum of 160 MetS events). Statistical significance was defined as p < 0.05 throughout the study.

## Results

Participants were on average 44 years old, and half (50%) were women (Table 1). The mean PHDS was 4.0 points, and 67% of participants reported no active commuting to work or school. The prevalence of MetS was 33%. Only 4% of participants reported high adherence to both PHD and active commuting (Figure 2), whereas 30% belonged to the low-adherence category in both lifestyles. The correlation between PHDS and active commuting was low (r=0.14, p<0.001).

**Table 1.** Study sample.

| **Characteristics** | **All** | **Men** | **Women** | **p-value** |
|---|---|---|---|---|
| N | 2095 (100%) | 921 (50.5%) | 1174 (49.5%) | 0.723 |
| Age | 44.2 (14.9) | 44.2 (15.2) | 44.2 (14.7) | 0.980 |
| Body mass index (kg/m<sup>2</sup>) | 27.6 (5.5) | 27.7 (4.9) | 27.4 (6.0) | 0.265 |
| Marital status |  |  |  | **0.001** |
| Not married | 735 (42.5%) | 320 (44.8%) | 415 (40.1%) |  |
| Married | 1044 (43.1%) | 489 (43.9%) | 555 (42.3%) |  |
| Divorced/widowed | 295 (14.4%) | 100 (11.3%) | 195 (17.6%) |  |
| Educational attainment |  |  |  | 0.910 |
| Low | 686 (37.8%) | 290 (37.3%) | 396 (38.3%) |  |
| Medium | 714 (32.6%) | 317 (32.9%) | 397 (32.2%) |  |
| High | 695 (29.7%) | 314 (29.8%) | 381 (29.5%) |  |
| Income satisfaction |  |  |  | 0.728 |
| Very satisfied | 260 (10.0%) | 113 (9.5%) | 147 (10.5%) |  |
| Satisfied | 779 (33.8%) | 359 (34.1%) | 420 (33.5%) |  |
| Somewhat satisfied | 727 (37.3%) | 319 (38.6%) | 408 (36.1%) |  |
| Unsatisfied | 259 (14.2%) | 100 (13.3%) | 159 (15.2%) |  |
| Very unsatisfied | 70 (4.6%) | 30 (4.5%) | 40 (4.8%) |  |
| Living area |  |  |  | 0.051 |
| Rural | 421 (19.6%) | 173 (17.8%) | 248 (21.5%) |  |
| Urban | 1674 (80.4%) | 748 (82.2%) | 926 (78.5%) |  |
| **Lifestyles** |  |  |  |  |
| Smoking |  |  |  | **<0.001** |
| Current | 375 (21.7%) | 208 (26.1%) | 167 (17.2%) |  |
| Former | 508 (23.4%) | 272 (27.0%) | 236 (19.7%) |  |
| Never | 1212 (54.9%) | 441 (46.9%) | 771 (63.0%) |  |
| Alcohol consumption (g/week) | 12.0 [0.0, 60.0] | 24.0 [0.0, 96.0] | 12.0 [0.0, 36.0] | **<0.001** |
| Regular leisure-time exercise | 640 (30.5%) | 331 (34.9%) | 309 (26.0%) | **<0.001** |
| Planetary health diet score (points) | 4.0 (1.7) | 3.5 (1.5) | 4.4 (1.8) | **<0.001** |
| Active commuting |  |  |  |  |
| No active commuting | 1406 (66.5%) | 676 (70.3%) | 730 (62.6%) | **0.001** |
| Among participants with active commuting (MET-h/week) | 9.2 (6.8) | 9.2 (6.8) | 9.2 (6.7) | 0.901 |
| **Metabolic health** |  |  |  |  |
| Waist circumference (cm) | 94.0 (15.3) | 98.3 (14.1) | 89.5 (15.2) | **<0.001** |
| Triglycerides (mmol/L) | 1.2 [0.9, 1.6] | 1.3 [0.9, 1.9] | 1.1 [0.8, 1.4] | **<0.001** |
| High-density lipoprotein (mmol/L) | 1.5 (0.4) | 1.3 (0.3) | 1.6 (0.4) | **<0.001** |
| Fasting glucose (mmol/L) | 5.6 [5.3, 5.9] | 5.7 [5.4, 6.0] | 5.4 [5.2, 5.8] | **<0.001** |
| Systolic blood pressure (mmHg) | 130.1 (16.1) | 133.3 (14.9) | 126.9 (16.6) | **<0.001** |
| Diastolic blood pressure (mmHg) | 79.6 (9.6) | 81.3 (9.3) | 77.9 (9.7) | **<0.001** |
| Metabolic syndrome | 733 (33.3%) | 390 (39.6%) | 343 (27.0%) | **<0.001** |

Values are unweighted frequencies (n) and weighted percentages for categorical variables, and weighted means and standard deviations (SD) for normally distributed variables or medians and interquartile range [IQR] for skewed variables. Statistically significant sex-differences are highlighted with **bold.**

**Figure 2.**
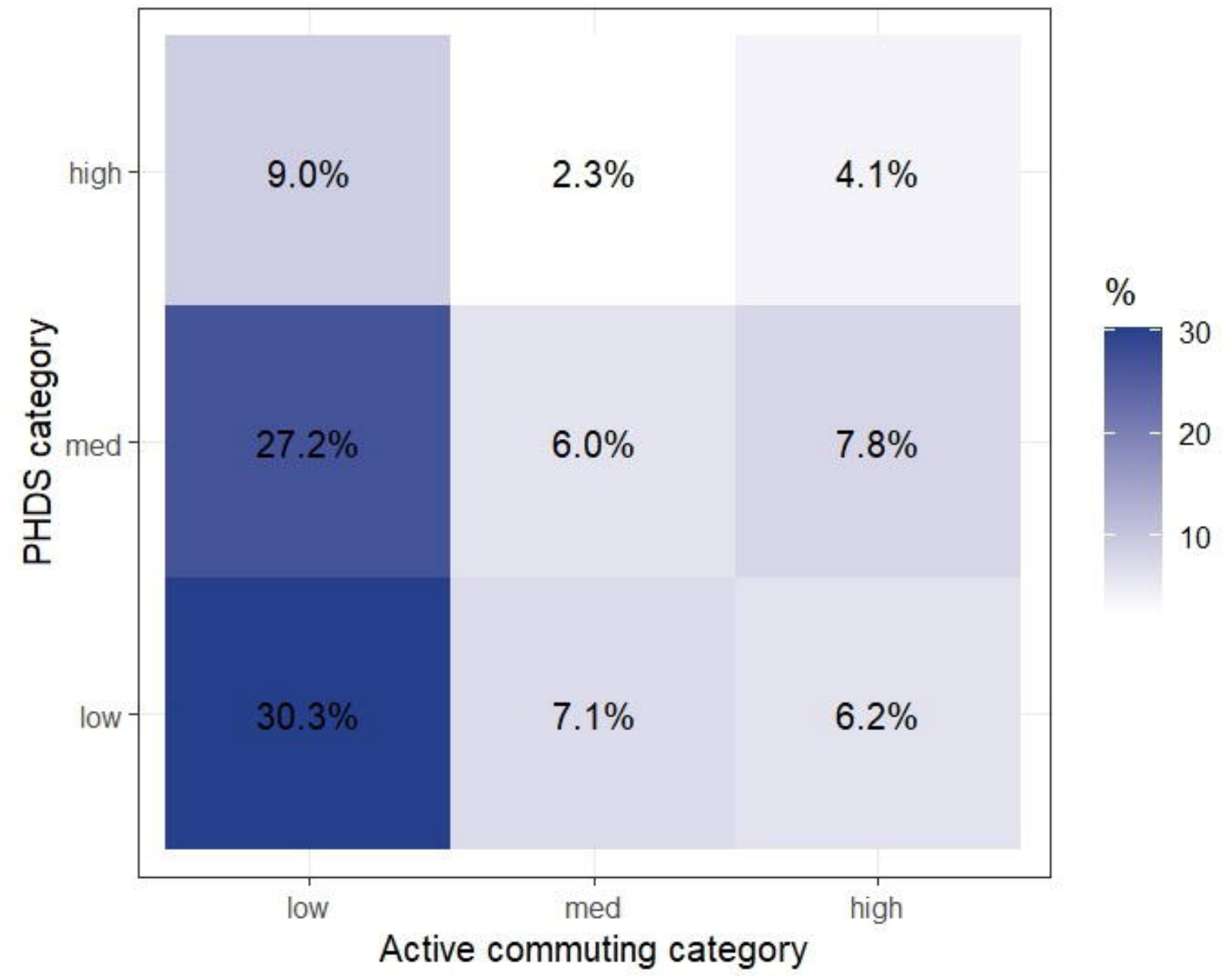
Weighted prevalences in each joint category. Planetary health diet score (PHDS), low: 0–3 points, medium (med): 4–5 points, high: >5 points; Active commuting, low: 0 MET-h/week, med: >0–7.5 MET-h/week, high: >7.5 MET-h/week

### Joint associations of planetary health diet and active commuting with MetS

Joint analyses showed that high adherence to both PHD and active commuting was associated with the lowest odds of MetS (OR 0.31 [95% CI 0.14, 0.69]) compared with the low-adherence category in the model 3 (Figure 3). Odds of MetS were below one across all joint lifestyle categories, although not all joint categories reached conventional statistical significance. Estimates from Models 1 and 2 followed a similar pattern and are presented in Supplemental Figure 2.

**Figure 3.**
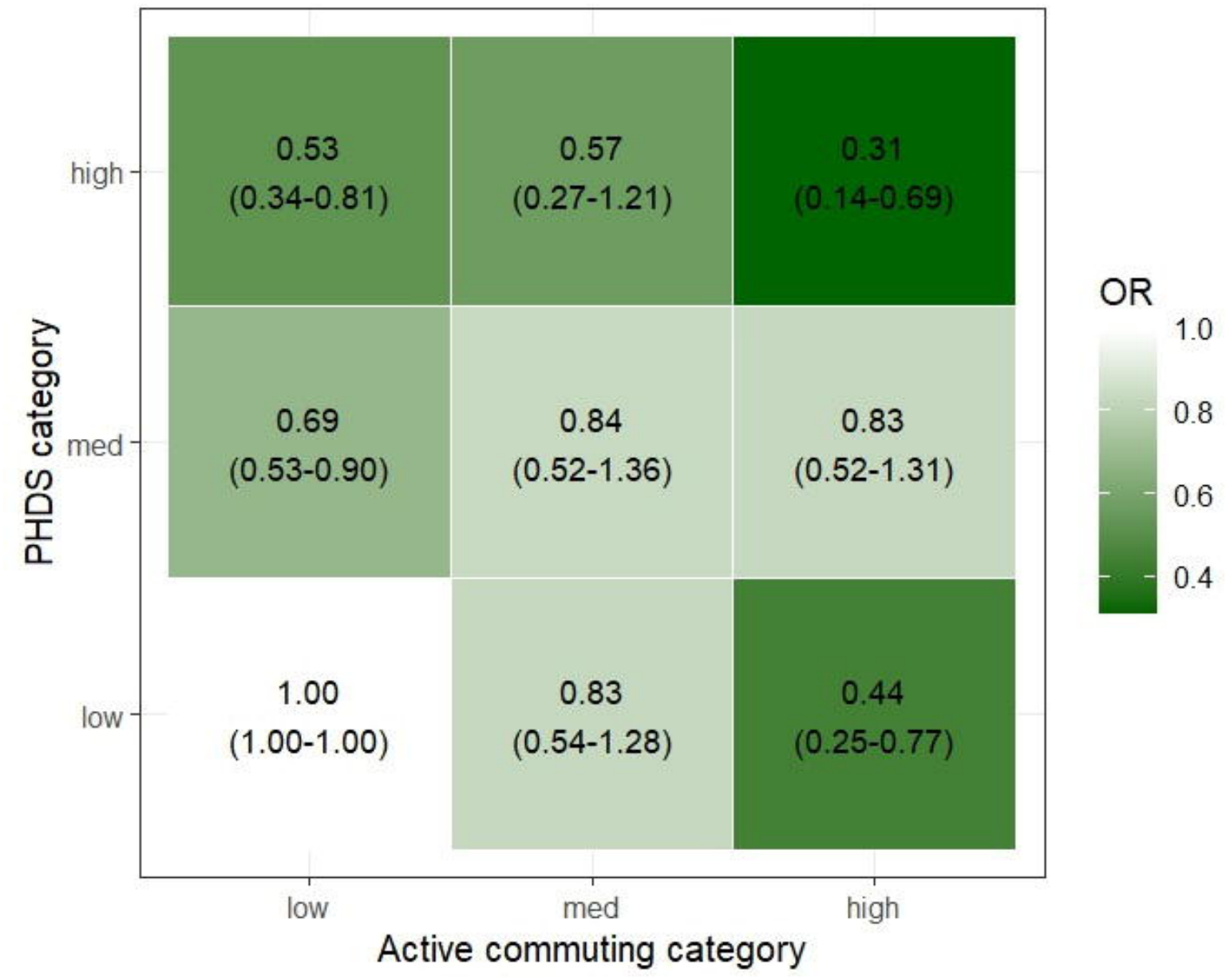
Odds ratios (95% confidence intervals) for MetS in each joint category (reference group: low adherence to both lifestyles). Planetary health diet score (PHDS), low score: 0–3 points, medium score: 4–5 points, high score: >5 points; Active commuting, low 0 MET-h/week, medium >0–7.5 MET-h/week, high >7.5 MET-h/week. Model 3 was adjusted for age, sex, marital status, living region, educational attainment, income satisfaction, smoking status, alcohol consumption, and being a regular leisure-time exerciser.

### Associations of planetary health diet and active commuting with individual metabolic markers

Both higher PHDS and higher active commuting were associated with lower waist circumference (model 3: β -0.90 [-1.33, -0.46] and β -0.25 [-0.36, -0.14], respectively) (Table 2). Higher PHDS was associated with lower triglycerides (log-transformed β -0.02 [-0.03, -0.01]), systolic blood pressure (β -0.63 [-1.04, -0.21]) and diastolic blood pressure (β -0.51 [-0.77, -0.26]), while active commuting was not. Higher active commuting had a statistically significant association with more favorable HDL (β 0.004 [0.001, 0.007]), while PHDS was not. Neither lifestyle was associated with fasting glucose levels. In model 3, there was a statistically significant, albeit weak, interaction between PHDS and active commuting in relation to waist circumference (β interaction: 0.05 [0.00, 0.11], p interaction = 0.042). Rather than indicating a synergistic association, the positive interaction term suggested that the inverse association of PHDS with waist circumference weakened slightly with increasing active commuting, and vice versa (Table 2).

**Table 2.** Associations between sustainable lifestyles and metabolic health indicators.

|  | **Model 1** | **Model 2** | **Model 3** |
|  | **β (95% CI)** | **β (95% CI)** | **β (95% CI)** |
|---|---|---|---|
| **Waist circumference (cm)** |  |  |  |
| Planetary health diet score (points) | **-0.96 (-1.39, -0.54)<sup>#</sup>** | **-0.94 (-1.39, -0.49)<sup>&</sup>** | **-0.90 (-1.33, -0.46)†** |
| Active commuting (MET-h/week) | **-0.25 (-0.39, -0.11)<sup>#</sup>** | **-0.28 (-0.40, -0.17)<sup>&</sup>** | **-0.25 (-0.36, -0.14)†** |
| **Triglycerides (log-transformed)** |  |  |  |
| Planetary health diet score (points) | -**0.03 (-0.04, -0.01)<sup>§</sup>** | **-0.03 (-0.04, -0.01)** | **-0.02 (-0.03, -0.01)** |
| Active commuting (MET-h/week) | -0.00 (-0.01, 0.01)**<sup>§</sup>** | **-0.00 (-0.01, -0.00)** | -0.00 (-0.01, 0.00) |
| **High-density lipoprotein (mmol/L)** |  |  |  |
| Planetary health diet score (points) | 0.01 (-0.00, 0.02) | **0.01 (0.00, 0.02)** | 0.01 (-0.00, 0.02) |
| Active commuting (MET-h/week) | 0.00 (-0.00, 0.01) | **0.00 (0.00, 0.01)** | **0.00 (0.00, 0.01)** |
| **Fasting glucose (log-transformed)** |  |  |  |
| Planetary health diet score (points) | -0.00 (-0.01, 0.00) | -0.00 (-0.01, 0.00) | -0.00 (-0.01, 0.00) |
| Active commuting (MET-h/week) | -0.00 (-0.00, 0.00) | -0.00 (-0.00, 0.00) | -0.00 (-0.00, 0.00) |
| **Systolic blood pressure (mmHg)** |  |  |  |
| Planetary health diet score (points) | **-0.83 (-1.24, -0.42)** | **-0.63 (-1.04, -0.23)** | **-0.63 (-1.04, -0.21)** |
| Active commuting (MET-h/week) | -0.07 (-0.18, 0.04) | -0.07 (-0.18, 0.05) | -0.07 (-0.19, 0.05) |
| **Diastolic blood pressure (mmHg)** |  |  |  |
| Planetary health diet score (points) | **-0.66 (-0.95, -0.37)** | **-0.53 (-0.79, -0.27)** | **-0.51 (-0.77, -0.26)** |
| Active commuting (MET-h/week) | 0.01 (-0.08, 0.09) | -0.02 (-0.09, 0.05) | -0.01 (-0.09, 0.06) |

Values are weighted main effects calculated with a linear regression. Statistically significant associations are highlighted with **bold.** Model 1: adjusted for age, sex. Model 2: adjusted additionally for marital status, living region, educational attainment, and income satisfaction, Model 3: adjusted additionally for smoking status, alcohol consumption, and regular leisure-time physical activity. The planetary health diet score × active commuting interaction was tested additionally in separate models: #, Planetary health diet score × active commuting interaction term β: 0.08 (0.02, 0.14), p=0.011; &, β: 0.06 (0.00, 0.11), p=0.042; †, β 0.05 (0.00, 0.11), p=0.042; §, β: 0.00 (0.00, 0.01), p=0.043.

## Discussion

In this study, higher adherence to both the PHD and active commuting was associated with lower odds of MetS in a population-based sample of Finnish adults, with the lowest odds observed among participants with high adherence to both behaviors. Both PHDS and active commuting were favorably associated with individual metabolic health markers, including waist circumference, triglycerides, HDL cholesterol, systolic blood pressure and diastolic blood pressure, except for fasting glucose. These findings suggest that aligning everyday dietary and commuting behaviors with planetary health may be associated with better metabolic health.

Previous studies have shown that PHDS and active commuting are associated with metabolic health when separately examined,^12,13^ but limited data exists on health associations of combined sustainable lifestyles. This study is among the first, with findings suggesting beneficial associations with metabolic health for higher adherence to PHD and active commuting. Specifically, high adherence to both PHD and active commuting was associated with considerably lower odds for MetS compared with low adherence to both. High adherence in this case corresponds to following the PHD for six or more food groups out of a total of 13 and fulfilling the physical activity guidelines by commuting actively to work or school (at least 150 minutes of moderate intensity activity per week). Supporting the relevance of both sustainable lifestyles to metabolic health, we also observed favourable associations of PHDS and active commuting with individual metabolic indicators.

The relatively small number of participants with both high PHDS and active commuting suggests that adopting these behaviours may be challenging. Dietary habits and commuting practices are often deeply embedded in daily routines and influenced by factors such as time constraints, convenience, the built environment, and social norms, which may make long-term behaviour change difficult.^31,32^ Rather than relying solely on individual motivation, supportive environmental and policy conditions may therefore be important for enabling and sustaining behavioural change. Consistent with this, a review suggests that the most effective approaches for transport behaviour change combine incentives with policy or environmental measures, but overall, top-down, i.e. “stick” approaches appear more effective than bottom-up, i.e. “carrot” approaches.^33^ At the individual level, however, greater emphasis on personal health benefits may increase acceptability, as climate-focused lifestyle counselling has been perceived less favourably than counselling framed around personal health benefits.^34^

From a public health perspective, maintaining a healthy metabolic milieu and preventing MetS are important, as MetS is associated with accelerated biological ageing,^35^ incident type 2 diabetes, and cardiovascular disease.^36,37^ MetS is characterized by several cardiometabolic risk factors, including insulin resistance, visceral adiposity, atherogenic dyslipidemia, and hypertension.^30^ These risk factors tend to cluster and respond similarly to lifestyle modifications, a phenomenon that suggests shared underlying mechanisms.^38^ The observed associations of both PHDS and active commuting with better metabolic health are biologically plausible. Healthy dietary patterns may improve metabolic health through multiple pathways, including reduced systemic inflammation, improved insulin sensitivity, lower adiposity, and favorable effects on lipid metabolism and blood pressure regulation.^39^ Similarly, physical activity induces numerous physiological responses, including increased anti-inflammatory cytokine production, enhanced fatty acid oxidation, improved glucose uptake, and nitric oxide-mediated improvements in vascular tone.^40,41^ Over time, these responses contribute to beneficial physiological adaptations and reductions in elevated blood pressure, obesity, hyperlipidemia, and insulin resistance.^40,41^ Although this study showed associations of both sustainable lifestyles with metabolic health indicators, we found no evidence of synergistic effects.

Climate change mitigation through sustainable food and transport systems can provide substantial health co-benefits.^42^ However, current global recommendations incorporate sustainability considerations into nutritional recommendations but not yet into physical activity guidelines.^29^ Efforts to integrate sustainability into national physical activity guidelines have recently been initiated, and calls have been made to align physical activity promotion more closely with planetary health.^43^ Up to this point, physical activity guidelines have traditionally relied on individual health-oriented medical evidence and exercise as the preferred source of physical activity. Reviews have shown that physical activity can, however, be a source of carbon emissions or environmental harm, for example, when using motorized means of transport when travelling to nature parks or sport facilities, or through the building and maintenance of sport-related infrastructure.^44^ Scenario modelling studies suggest that replacing short car trips with walking and cycling could yield substantial health benefits and healthcare cost savings,^45,46^ but more data are needed on other potential types of planetary health-aligned physical activities.

## Strengths and limitations

This study has several strengths, including its population-based sampling and data on dietary and commuting habits over the past year. Clinical data on metabolic health are a considerable strength. This study is, however, not without limitations. The exposures were based on self-reported questionnaires, and although the psychometric properties of the exposure measures have been tested, recall and social desirability bias may remain,^47^ along with potential misclassification of lifestyle groups. Healthy lifestyles typically cluster, and previous reports indicate that healthy low-carbon lifestyles also cluster.^48^ Therefore, despite adjustment for key confounders, residual confounding may remain that we were unable to control for in this study. We also note that the cross-sectional design cannot identify causal relationships between the exposures and outcomes. While PHDS is an index and variations of it are increasingly adopted across the globe, no similar index is currently available for planetary health physical activity. Thus, we used active commuting as the domain of sustainable physical activity in this study.

## Conclusions

Higher adherence to both the PHD and active commuting was associated with lower odds of MetS and a more favorable metabolic status. These findings suggest that dietary and commuting behaviors aligned with planetary health may also be associated with better metabolic health.

## Declarations

## Data Availability

The data that support the findings of this study are available from the Finnish Social and Health Data Permit Authority Findata. Restrictions apply to the availability of these data, which were used under licence for this study. Data are available at https://findata.fi/en/ with the permission of Findata.

## Acknowledgements

The authors would like to express their sincere appreciation to the participants of the study, and the personnel responsible for data collection.

## Ethics approval and consent to participate

The ethical reviews were conducted by the Institutional Review Board (IRB) of THL and Helsinki and Uusimaa Hospital District Regional Committee on Medical Research Ethics (decision number HUS/900/2022). The study was conducted in accordance with the Declaration of Helsinki. All participants have provided written informed consent.

## Authors’ Contributions

All authors contributed to the study conception and design. TS provided the planetary health diet score. LJ prepared the active commuting calculation pipeline. Statistical analyses were performed by LJ in consultation with PT and JIH. LJ drafted the manuscript, and all authors critically reviewed and revised it for important intellectual content. All authors read and approved the final manuscript.

