## Supplemental for "Joint associations of planetary health diet and active commuting with metabolic health: A cross-sectional analysis of the Healthy Finland Study"

### Supplement

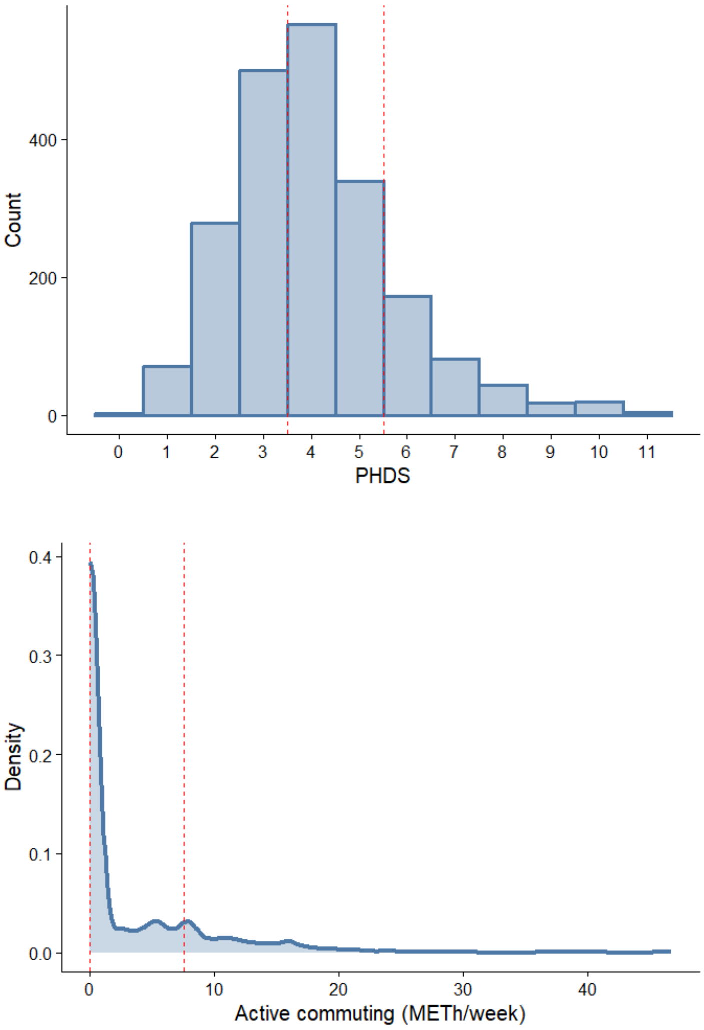


Supplemental Figure 1. Distributions of planetary health diet score (PHDS) (upper panel) and active commuting (lower panel) with thresholds for low, medium, and high marked in red. PHDS low score: 0–3 points (n=852), med score: 4–5 points (n=905), high score: >5 points (n=338); Active commuting, low 0 MET-h/week (n=1406), med >0–7.5 MET-h/week (n=333), high >7.5 MET-h/week (n=356).

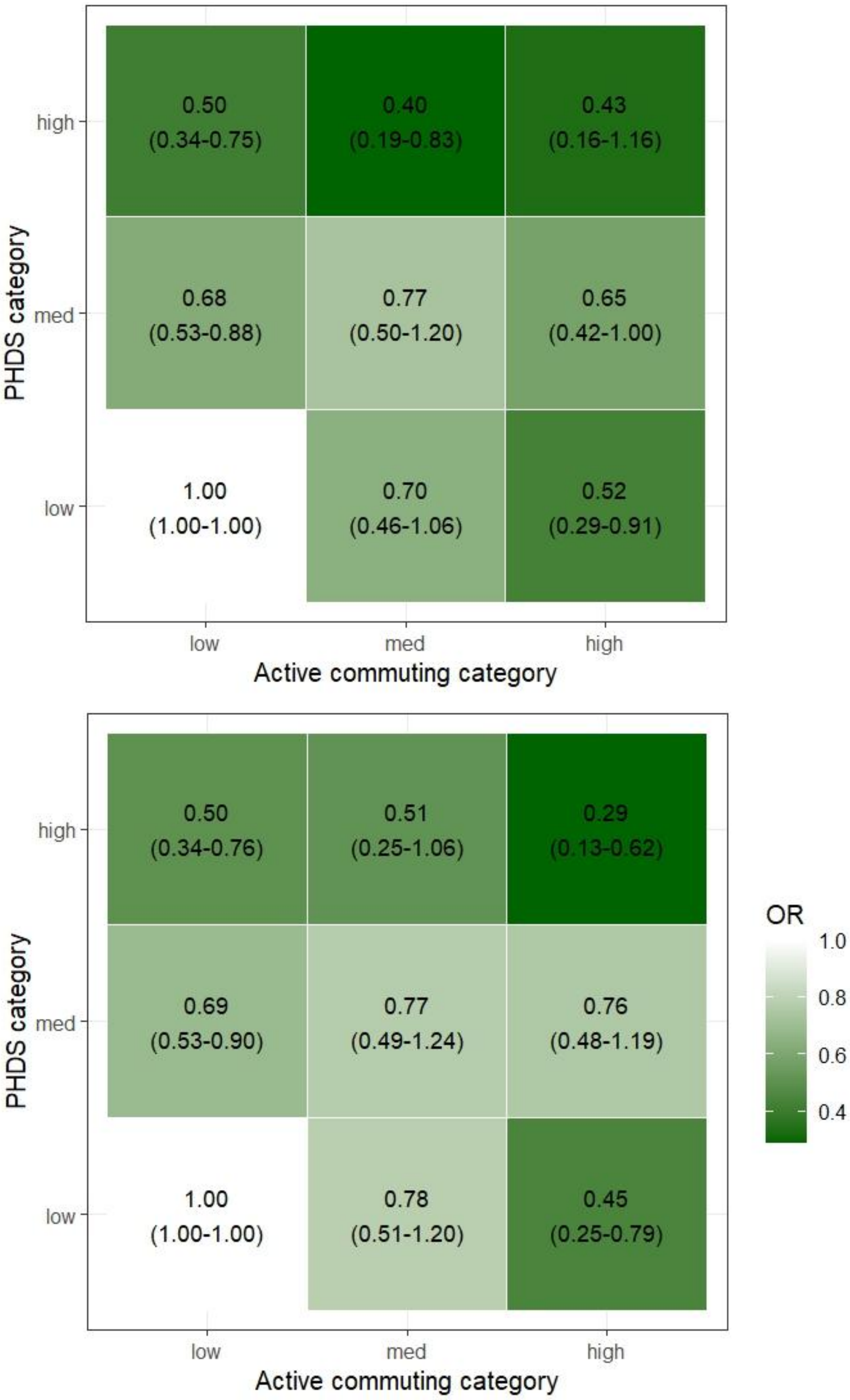


Supplemental Figure 2. Weighted odds ratios (95% confidence intervals) for MetS in each joint category (reference group: low adherence to both lifestyles). Planetary health diet score (PHDS), low score: 0–3, medium score: 4–5, high score: >5; Active commuting, low 0 MET-h/week, medium >0–7.5 MET-h/week, high >7.5 MET-h/week. Model 1 (upper panel) adjusted for age and sex. Model 2 (lower panel) adjusted additionally for marital status, living region, educational attainment, and income satisfaction.

#### ***Unweighted supplemental results***

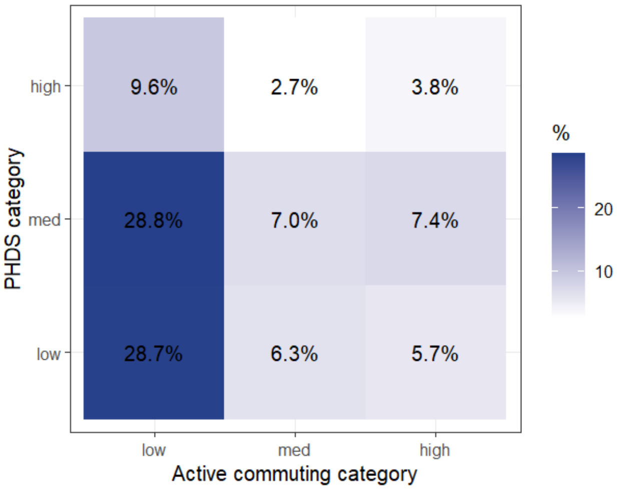


Supplemental Figure 3. Unweighted prevalences of joint categories. Planetary health diet score (PHDS), low: 0–3 points, medium: 4–5 points, high: >5 points; Active commuting, low: 0 MET-h/week, medium: >0–7.5 MET-h/week, high: >7.5 MET-h/week

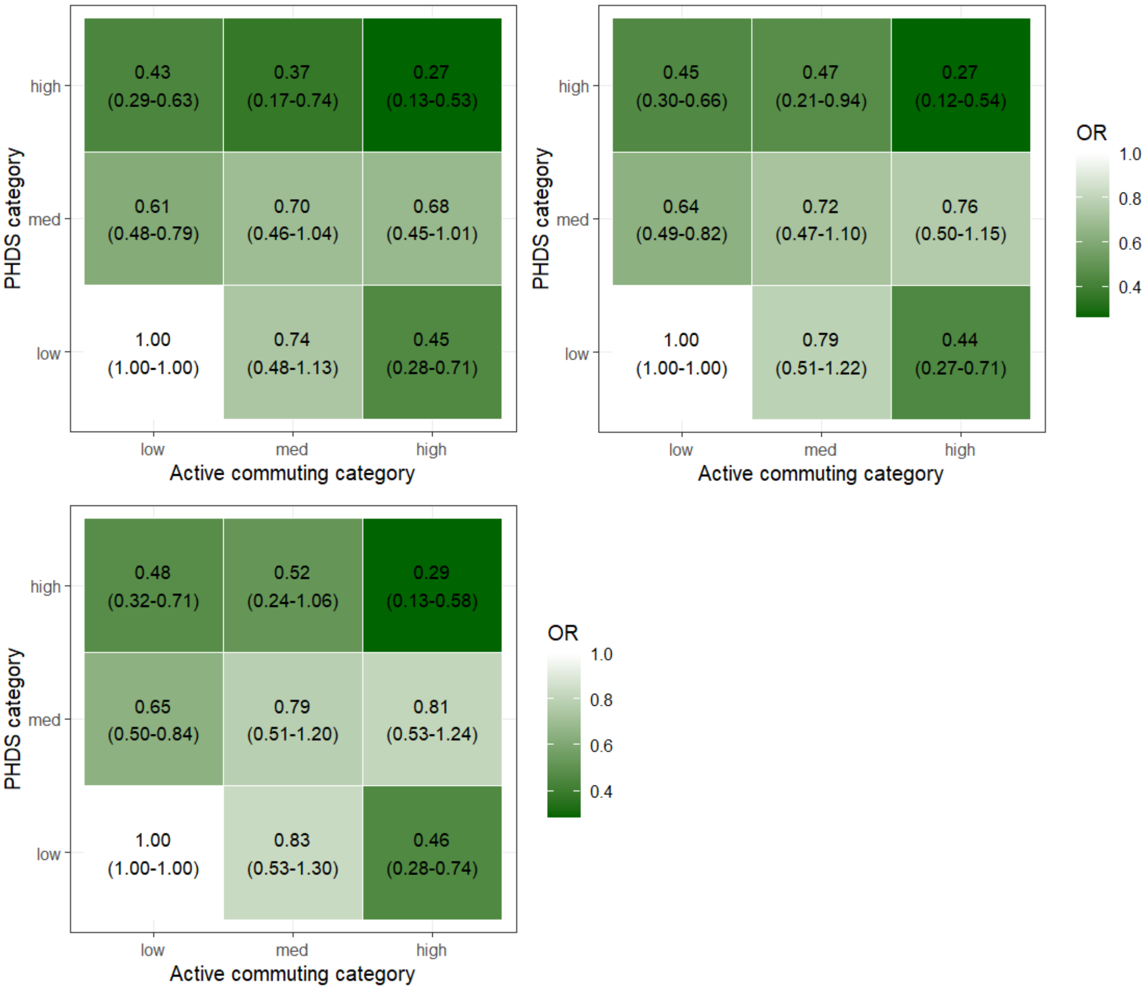


Supplemental Figure 4. Unweighted odds ratios (95% confidence intervals) for MetS in joint categories (reference group: low adherence to both lifestyles). Planetary health diet score (PHDS), low score: 0–3, medium score: 4–5, high score: >5; Active commuting, low 0 MET-h/week, medium >0–7.5 MET-h/week, high >7.5 MET-h/week. Model 1 (upper left) adjusted for age, sex. Model 2 (upper right) adjusted additionally for marital status, living region, educational attainment, and income satisfaction, Model 3 (lower left) adjusted additionally for smoking status, alcohol consumption, and regular leisure-time physical activity.

Supplemental Table 1. Unweighted study sample characteristics

| **Characteristics** | **All** | **Men** | **Women** | **p-value** |
|---|---|---|---|---|
| N | 2095 (100%) | 921 (44.0%) | 1174 (56.0%) | **<0.001** |
| Age | 47.0 (14.7) | 47.9 (15.3) | 46.4 (14.2) | **0.023** |
| Body mass index ($kg/m^2$) | 27.7 (5.4) | 27.8 (4.7) | 27.7 (5.9) | 0.615 |
| Marital status | | | | **<0.001** |
| Not married | 735 (35.4%) | 320 (35.2%) | 415 (35.6%) | |
| Married | 1044 (50.3%) | 489 (53.8%) | 555 (47.6%) | |
| Divorced/widowed | 295 (14.2%) | 100 (11.0%) | 195 (16.7%) | |
| Educational attainment | | | | 0.531 |
| Low | 686 (32.7%) | 290 (31.5%) | 396 (33.7%) | |
| Medium | 714 (34.1%) | 317 (34.4%) | 397 (33.8%) | |
| High | 695 (33.2%) | 314 (34.1%) | 381 (32.5%) | |
| Income satisfaction | | | | 0.343 |
| Very satisfied | 260 (12.4%) | 113 (12.3%) | 147 (12.5%) | |
| Satisfied | 779 (37.2%) | 359 (39.0%) | 420 (35.8%) | |
| Somewhat satisfied | 727 (34.7%) | 319 (34.6%) | 408 (34.8%) | |
| Unsatisfied | 259 (12.4%) | 100 (10.9%) | 159 (13.5%) | |
| Very unsatisfied | 70 (3.3%) | 30 (3.3%) | 40 (3.4%) | |
| Living area | | | | 0.203 |
| Rural | 421 (20.1%) | 173 (18.8%) | 248 (21.1%) | |
| Urban | 1674 (79.9%) | 748 (81.2%) | 926 (78.9%) | |
| **Lifestyles** | | | | |
| Smoking | | | | **<0.001** |
| Current | 375 (17.9%) | 208 (22.6%) | 167 (14.2%) | |
| Former | 508 (24.2%) | 272 (29.5%) | 236 (20.1%) | |
| Never | 1212 (57.9%) | 441 (47.9%) | 771 (65.7%) | |
| Alcohol consumption (g/week) | 12.0 [0.0, 60.0] | 36.0 [0.0, 96.0] | 12.0 [0.0, 36.0] | **<0.001** |
| Regular leisure-time exercise | 640 (30.5%) | 331 (35.9%) | 309 (26.3%) | **<0.001** |
| Planetary health diet score (points) | 4.0 (1.7) | 3.6 (1.5) | 4.4 (1.8) | **<0.001** |
| Active commuting | | | | |
| No active commuting | 1406 (67.1%) | 676 (73.4%) | 730 (62.2%) | **<0.001** |
| Among participants with active commuting (MET-h/week) | 9.0 (6.6) | 8.9 (6.3) | 9.1 (6.6) | 0.758 |
| **Metabolic health** | | | | |
| Waist circumference (cm) | 94.3 (15.0) | 99.3 (13.6) | 90.5 (14.9) | **<0.001** |
| Triglycerides (mmol/L) | 1.2 [0.9, 1.6] | 1.3 [1.0, 1.9] | 1.1 [0.8, 1.5] | **<0.001** |
| High-density lipoprotein (mmol/L) | 1.5 (0.4) | 1.3 (0.3) | 1.6 (0.4) | **<0.001** |
| Fasting glucose (mmol/L) | 5.6 [5.3, 5.9] | 5.7 [5.4, 6.1] | 5.4 [5.2, 5.8] | **<0.001** |
| Systolic blood pressure (mmHg) | 131.0 (15.0) | 134.5 (15.4) | 128.2 (17.0) | **<0.001** |
| Diastolic blood pressure (mmHg) | 79.9 (9.5) | 81.3 (9.2) | 78.4 (9.5) | **<0.001** |
| Metabolic syndrome | 733 (35.3%) | 390 (42.3%) | 343 (29.2%) | **<0.001** |

Values are frequencies (n) and unweighted percentages for categorical variables, and unweighted means and standard deviations (SD) for normally distributed variables or medians and interquartile range [IQR] for skewed variables. Statistically significant sex-differences are highlighted with **bold.**

Supplemental Table 2. Associations between sustainable lifestyles and metabolic health indicators

| | **Model 1** | **Model 2** | **Model 3** |
| --- | --- | --- | --- |
| | **β (95% CI)** | **β (95% CI)** | **β (95% CI)** |
| **Waist circumference (cm)** | | | |
| Planetary health diet score (points) | **-1.31 (-1.66, -0.97)**[#] | **-1.26 (-1.60, -0.91)**[&] | **-1.16 (-1.51, -0.82)†** |
| Active commuting (MET-h/week) | **-0.26 (-0.36, -0.15)**[#] | **-0.25 (-0.35, -0.14)**[&] | **-0.22 (-0.32, -0.11)†** |
| **Triglycerides (log-transformed)** | | | |
| Planetary health diet score (points) | **-0.03 (-0.04, -0.02)** | **-0.03 (-0.04, -0.02)** | **-0.02 (-0.04, -0.01)** |
| Active commuting (MET-h/week) | -0.00 (-0.01, 0.01) | -0.00 (-0.01, 0.00) | -0.00 (-0.01, 0.00) |
| **High-density lipoprotein (mmol/L)** | | | |
| Planetary health diet score (points) | **0.01 (0.00, 0.02)** | **0.01 (0.00, 0.02)** | **0.01 (0.00, 0.02)** |
| Active commuting (MET-h/week) | **0.00 (0.00, 0.01)** | **0.00 (0.00, 0.01)** | **0.00 (0.00, 0.01)** |
| **Fasting glucose (log-transformed)** | | | |
| Planetary health diet score (points) | **-0.00 (-0.01, -0.00)** | **-0.00 (-0.01, -0.00)** | **-0.00 (-0.01, -0.00)** |
| Active commuting (MET-h/week) | -0.00 (-0.00, 0.00) | -0.00 (-0.00, 0.00) | -0.00 (-0.00, 0.00) |
| **Systolic blood pressure (mmHg)** | | | |
| Planetary health diet score (points) | **-0.83 (-1.22, -0.44)** | **-0.70 (-1.10, -0.30)** | **-0.69 (-1.09, -0.29)** |
| Active commuting (MET-h/week) | -0.07 (-0.19, 0.05) | -0.05 (-0.17, 0.07) | -0.05 (-0.17, 0.07) |
| **Diastolic blood pressure (mmHg)** | | | |
| Planetary health diet score (points) | **-0.63 (-0.87, -0.40)** | **-0.57 (-0.81, -0.33)** | **-0.54 (-0.78, -0.30)** |
| Active commuting (MET-h/week) | -0.01 (-0.09, 0.06) | -0.01 (-0.09, 0.06) | -0.01 (-0.08, 0.06) |

Values are unweighted main effects calculated with a linear regression. Statistically significant associations highlighted with **bold.** Model 1 adjusted for age, sex. Model 2 adjusted additionally for marital status, living region, educational attainment, and income satisfaction, Model 3 adjusted additionally for smoking status, alcohol consumption, and regular leisure-time physical activity. The planetary health diet score × active commuting interaction was tested additionally in separate models: #, Planetary health diet score x active commuting interaction term β: 0.07 (0.02, 0.13), $p=0.010$; &, β: 0.07 (0.01, 0.12), $p=0.020$; †, β 0.06 (0.01, 0.11), $p=0.033$.
